# Acquaintance Referral Can Reduce Time Required for Vaccine Efficacy Trials

**DOI:** 10.64898/2026.12.15.26370257

**Authors:** Akihiro Nishi, Hiroyasu Ando, Nicholas Cassol-Pawson, Timothy F. Brewer, Lauren A. Meyers, Nicholas A. Christakis, A. James O’Malley, Akira Endo

**Author notes:** Address for correspondence: Akihiro Nishi, Department of Epidemiology, University of California, Los Angeles, CA, 90095, USA.

## Abstract

The Coalition for Epidemic Preparedness Innovation (CEPI) aims to have new vaccines available within 100 days of the next pandemic pathogen. However, the Phase III trials for COVID-19 vaccines took 75 days or more. Therefore, novel methods are needed to reduce the time required for vaccine efficacy (VE) trials. Here, we propose trial participant recruitment methods that exploit the friendship paradox (the phenomenon that, on average, an individual’s acquaintances have more acquaintances than the individual). We used mobility-based network data from Portland, Oregon for our network-based simulations, and mimicked the COVID-19 epidemic in the US and a phase III trial in 2020. The results show that the proposed approach, in which seed individuals who initially express interest in contributing to a VE trial are not enrolled but instead refer their random acquaintances or best acquaintances (those maintaining the highest physical contacts) for trial participation, can reduce the time required to confirm VE by up to 5 and 17 days, respectively.

---

To accelerate the response to the next pandemic pathogen, the 100 Days Mission of the Coalition for Epidemic Preparedness Innovation (CEPI) aims to deliver new vaccines within 100 days of recognizing the pathogen [19, 9]. To meet this mission, the time available for a large-scale, event-based efficacy clinical trial (Phase III) will be more limited even than during the COVID-19 pandemic. After COVID-19 was first identified around December 2019, Moderna’s mRNA-1273 SARS-CoV-2 vaccine entered its Phase III trial on July 27, 2020 (N = 30,420) and reached the first cut-off on November 25, 2020 (Day 122), confirming 94.1% efficacy [4] (Pfizer-BioNTech’s BNT162b2 trial, with a larger sample of N = 43,548, reached its cut-off earlier, on October 9, 2020, Day 75, with 95.0% efficacy [18]). Throughout this study, we use Moderna’s trial as the reference design. To complete the entire course of vaccine development in 100 days, the 100 Days Mission states that Phase III trials should ideally be terminated within 21 days [19, 9].

*How can we shorten the time required for the vaccine efficacy (VE) trials?* Here, we focus on a challenge in the recruitment process: if enrolled participants have few or zero contacts with infectious individuals over the trial period – for example, because they stay at home and thus exhibit a lower or zero risk of infection – such a trial requires more time to terminate or a larger sample size is needed. Indeed, a conventional trial design uses advertisements to recruit study participants [4, 15, 1], and the individuals who express interest in participating and meet the eligibility criteria would exhibit a mixed risk of infection (the conventional method in Fig. 1, gray). Instead, if a VE trial could enroll individuals with a higher risk of infection, the time required for the trial would be reduced.

**Fig. 1.**
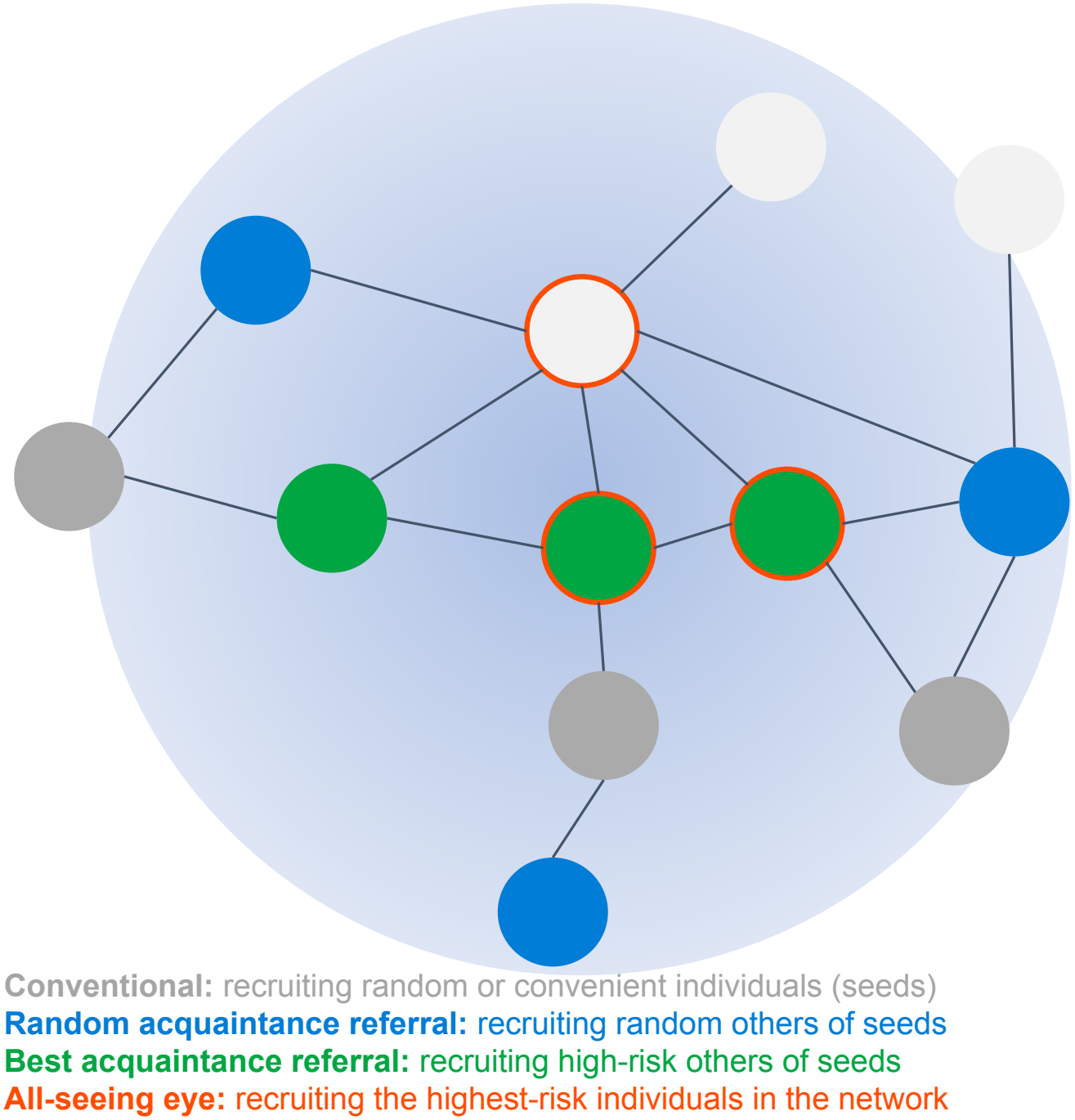
VE trial participants recruitment using four different methods. Here we consider a hypothetical scenario in which 3 participants will be selected from 12 individuals. Circles represent individuals and lines represent social contacts.

To do so, the present study proposes the acquaintance referral methods. Note that “acquaintances” include friends, family members, coworkers, or others, with whom the referrer makes regular physical contacts carrying potential risk of transmission. In the acquaintance referral method, “seed individuals” who find an advertisement for a VE trial, contact trial coordinators, and express interest in the trial (Fig. 1, gray) will not be actual participants enrolled for further random assignment, although they should be compensated. Instead, with the permission and support of the seed individuals, the trial coordinators will identify a random acquaintance of each seed individual, and the random acquaintance (Fig. 1, blue) will be enrolled as a participant (*random acquaintance referral*). The seed individuals contribute to peer-to-peer recruitment.

This method exploits the “friendship paradox” phenomenon, which states that, on average, individuals connected to a focal individual through social network ties have more connected individuals (acquaintances) than the focal individual [8]. For example, in Fig. 1., the three random acquaintances of the seed individuals (Fig. 1., blue) have a higher number of acquaintances ([2+1+4]/3=2.3) than the seed individuals (Fig. 1., gray) ([2+2+2]/3=2). The friendship paradox has been repeatedly confirmed in social networks in modern human societies [6]. It has been applied to the early detection of disease outbreaks [7, 11], targeting in health promotion interventions [3, 2, 14], and planning of vaccine allocation strategies [16]. However, it has not yet been combined with a clinical trial design. Since individuals connected to seed individuals have, on average, a higher number of contacts than the seed individuals, their risk of infection should also be higher. Therefore, given the same planned sample size of a VE trial, a group of random acquaintances will have better power than a group of seed individuals of the same size.

Next, in the *best acquaintance referral* method, seed individuals are asked to nominate an acquaintance who has the highest number of contacts among the seed individual’s social network (Fig. 1., green). That is, we can mobilize the knowledge that seed individuals have about people in their local networks and their behavioral patterns, which none of the conventional and random acquaintance referral methods utilize.

Finally, for benchmark, we prepare the all-seeing eye method, in which individuals maintaining the highest number of contacts in the entire population (i.e., the highest infection risk from the perspective of degree centrality) are selected daily (Fig. 1, green). This method is very unrealistic because it requires detailed knowledge of the physical contact patterns of the entire population, which is costly.

To compare the performance of our proposed methods, we employed a synthetic, static human network structure [5] for network-based simulations of a COVID-19-like respiratory disease epidemic in a community of around 1.5 million individuals. Then, we prepared realistic parameter values and calibrated some of them to reproduce the spread of COVID-19 in the US in a 180-day simulation between the beginning of May 2020 and the end of October 2020, assuming 30 days a month. In the default setting of the simulations, in which the conventional VE trials were conducted, we reproduced cumulative incidences of 1.396% on Day 1 and 2.800% on Day 90 [20], which is compatible with those of the US when Moderna’s trial was conducted (SI Fig. 1).

In the trial simulation, we mimicked Moderna’s trial of 30,420 individuals with a 1:1 ratio of placebo to vaccine [4]. Starting on August 1, 2020, denoted as Day 1, we administered 380 vaccines (a two-dose regimen with a three-week interval) and placebos daily until Day 80 (15,200 vaccines and 15,200 placebos). To simplify the simulation, we did not consider adverse events or dropouts. We assumed that the vaccine’s effect on preventing infections appears 14 days after the first dose administration and reaches a plateau 42 days after administering the first dose. We ran 200 simulations for each recruitment method. We calculated the degree (the number of contacts) distribution of the trial participants in each method (Fig. 2. A.), created Kaplan-Meier plots (Fig. 2. B.), and counted the number of simulations that rejected the null hypothesis of VE *>* 30% at the one-sided error rate of 0.025 (Fig. 2. C.)(following Moderna’s trial [4]).

**Fig. 2.**
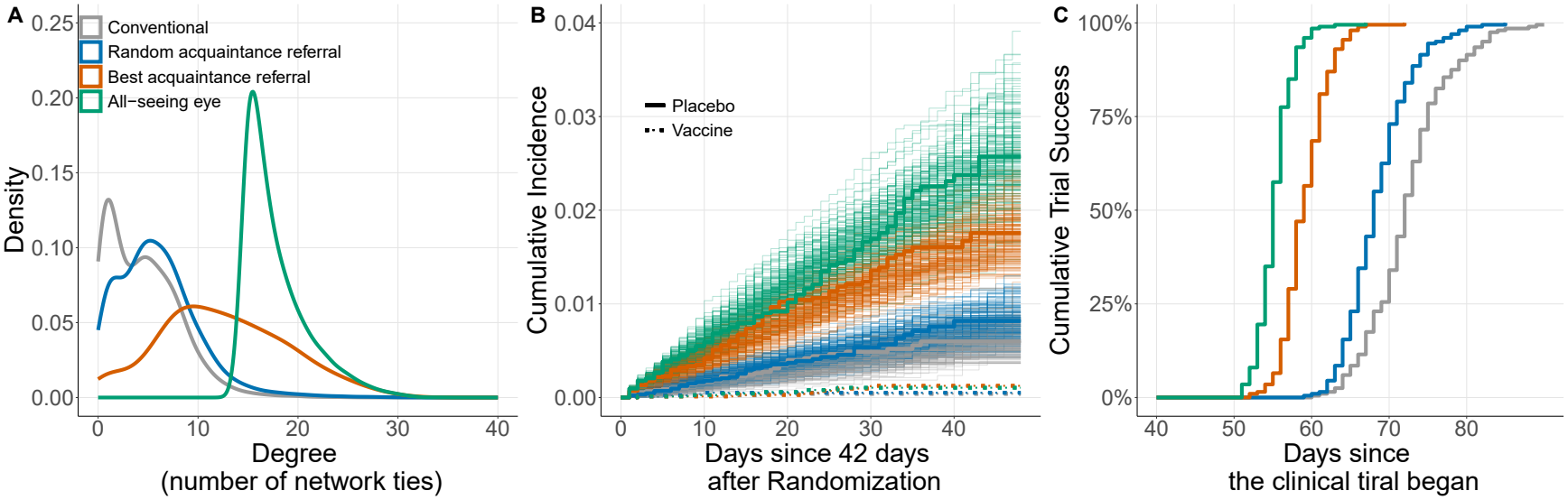
Simulation Results. Panel A summarizes the degree distributions across 4 strategies. Panel B depicts the Kaplan–Meier curves for time to infection in each strategy. Panel C reports the Kaplan–Meier curves for trials that successfully closed, yielding an estimated vaccine efficacy (VE) exceeding 30% under a one-sided error rate of 0.025. Gray, blue, red, and green denote, respectively, the conventional (random), *random acquaintance referral, best acquaintance referral*, and *all-seeing eye* recruitment strategies. The thick line in Panel B corresponds to the simulation run in which the cumulative incidence in the placebo group at Day 90 is equal to the median across all 200 simulation runs. Panel A presents the degree distribution for this selected simulation.

The results show that the *best* and *random acquaintance referral* methods achieve a substantial rightward shift of the degree distribution of the trial participants compared to the conventional method, but is not as clear as the *all-seeing eye* method, as expected (Fig. 2. A.). Reflecting the shifts in degree distribution, these methods achieve earlier hikes in cumulative incidence (Fig. 2. B.). Consequently, for example, on Day 70, the null hypothesis was rejected for the conventional method by 33.5% (67/200) of the simulations, for the *random acquaintance referral* method by 73% (146/200), for *the best acquaintance referral* method by 99.5% (199/200), and for the *all-seeing eye* method by 100% (200/200). Day 70 (October 10, 2020) is earlier than the first cut-off of Moderna’s trial, November 25, 2020. The 95% cumulative trial success (190 out of the 200 simulations could reject the null hypothesis) is achieved by the conventional method on Day 82, by the *random acquaintance referral* method on Day 76, by the *best acquaintance referral* method on Day 64, and by the *all-seeing eye* method on Day 59 (Fig. 2. C.). SI Methods section discussed further methodological limitations and challenges of the proposed methods in the real-world setting, some of which we addressed in the robustness tests.

In summary, the proposed *random* and *best acquaintance referral* methods reduce the time required for VE trials in our simulations by exploiting the friendship paradox. In these methods, individuals who find advertisements for VE trials in emails, media, social media, public transportation, or clinics will not be actual trial participants. This is in sharp contrast to conventional clinical trials, in which those who express interest will be enrolled as long as they meet the inclusion criteria. The proposed methods address a fundamental challenge of clinical trials conducted under epidemics, which inherently involve variation in the risk of infection among individuals [13]. The proposed methods can also be applied to VE trials for sexually transmitted infections, in which contact refers to a link between two individuals who have sexual contact. In addition, we also expect that they could work with clinical trials of other prophylactic drugs.

To be clear, even the *best acquaintance referral* method alone could not achieve the CEPI’s goal of completing Phase III trials within 21 days [19, 9] in this specific simulation setting, mainly because the vaccine/placebo administration and VE appearance take months. Therefore, enhancing VE trial administration and vaccine manufacturing capacity, for example, will be another critical factor in reducing the time required.

As a more practical extension of the *best acquaintance referral* proposed in this study, one could implement a version based not merely on the number of social contacts, but on characteristics more directly related to infection risk, such as the duration and intensity of contacts, particularly given that contact patterns may vary substantially over time [17, 12]. The use of referral-based recruitment to accelerate participant enrollment has long been discussed [10]. By leveraging social networks, such approaches may enable more rapid and efficient enrollment than strategies that attempt to directly identify and recruit high-risk groups.

## Data Availability

All data produced in the present study are available upon reasonable request to the authors

## Data and Software Availability

The code and available data will be available.

## Acknowledgements

We also acknowledge expert opinions from K. Ariyoshi and H. Oshitani.

