## Supplementary material for "Acquaintance Referral Can Reduce Time Required for Vaccine Efficacy Trials": SI Methods


Akihiro Nishi†

*Department of Epidemiology, University of California, Los Angeles, CA, 90095, USA.*

Hiroyasu Ando

*Department of Biostatistics, University of California, Los Angeles, CA, 90095, USA.*

Nicholas Cassol-Pawson

*Department of Epidemiology, University of California, Los Angeles, CA, 90095, USA.*

Timothy F. Brewer

*Department of Epidemiology, UCLA Fielding School of Public Health, Los Angeles, CA, 90095, USA.*

*Division of Infectious Diseases, David Geffen School of Medicine at UCLA, Los Angeles, CA, 90024, USA.*

Lauren A. Meyers

*Department of Integrative Biology, University of Texas at Austin, Austin, TX, 78712, USA.*

*Santa Fe Institute, Santa Fe, NM, 87501, USA.*

Nicholas A. Christakis

*Yale Institute for Network Science, Yale University, New Haven, CT, 06520, USA.*

*Department of Sociology, Yale University, New Haven, CT, 06520, USA.*

*Department of Statistics and Data Science, Yale University, New Haven, CT, 06520, USA.*

A. James O'Malley

*Department of Biomedical Data Science, Geisel School of Medicine at Dartmouth, Lebanon, NH, 03756, USA.*

*The Dartmouth Institute for Health Policy and Clinical Practice, Geisel School of Medicine at Dartmouth, Lebanon, NH, 03756, USA.*

Akira Endo

*Saw Swee Hock School of Public Health, National University of Singapore, 117549, Singapore.*

†*Address for correspondence:* Akihiro Nishi, Department of Epidemiology, University of California, Los Angeles, CA, 90095, USA. Email: akihironishi@ucla.edu

### 1. Data

The static network structure, used in our study, has 1,494,641 nodes with least one degree (network tie), which is based on the Transportation Analysis and Simulation System (TRANSIMS) that Los Alamos National Laboratory [3] developed. TRANSIMS assumes that public transportation infrastructure restricts and determines human mobility and behavior, mobilizes the data of time and location as well as census data in Portland, Oregon, and generates mocked social network dynamics.

### 2. Infectious disease dynamics

We used agent-based simulations with a network-based susceptible-exposed-infectious-recovered (SEIR) model to reproduce the spread of SARS-CoV-2 in the social network described above. The simulation started on May 1, 2020, and included the VE trial period between August 1 and October 31, 2020 (which mimics Moderna's Phase III trial period [2]).

The daily infection probability for a susceptible (S) individual is given by

$$P(\text{infection}) = 1 - (1 - p)^{X \cdot W},$$

where $p$ is the per-contact transmissibility, $X$ is the number of infectious connected neighbors, and $W$ denotes the edge weight representing connect intensity. Please note that this expression does not represent a hazard function. Instead, it specifies the daily infection probability induced by the discrete-time transmission mechanism via infectious connected neighbors.

Based on the parameters that we used elsewhere (fitted for the infection dynamics of Sierra Madre, California) [8], we have assumed that a transmissibility level (infection probability per contact per day) of 0.04458 [8], and an average infectiousness period of 3 day. Also, we assumed an asymptomatic ratio of 0.45 [9], and splitted the infectiousness period into the presymptomatic and post-symptomatic periods for symptomatic individuals [7].

We further aimed to fit with the case counts of the entire US between May 1 and October 31, 2020 by calibrating the number of nodes falling into the E compartment upon the beginning of the simulation as 1500, the number of weekly imported cases as 150, and the edge weight of 0.165. The list of the final parameter values is described in SI Table 1.

Finally, we confirmed that $\geq$ 90% of the simulation sets (i.e.,$\geq$ 180 out of 200 simulations) could achieve the real-world cumulative incidences of the US (1.396% on August 1, 2020, and 2.800% on October 31, 2020) within a $\pm$ 10% range. Please note that the cumulative incidences refer to symptomatic individuals during or after the post-symptomatic periods.

The infection spread in the conventional method is visualized in SI Fig. 1. Please note that here, we did not aim to construct a simulation model that can precisely predict the infection dynamics prospectively.

### 3. Four recruitment strategies

Among the 1,494,641 nodes in the social networks made above, 30,420 nodes were selected for study participants for a vaccine clinical trial or to seed individuals who would refer to study participants.

In the conventional method, we selected 380 nodes (individuals) per day at random from the entire social networks of the 1,494,641 nodes, starting on August 1, 2020 (Day 1) and ending on October 20, 2020 (Day 80) (a total of 30,420 nodes). The selection included those in the susceptible (S) or exposed (E) compartment on the selection date. This is based on the nature of the real-world trials [2]: COVID-19 PCR and antibody testing (100% accuracy) was operated before the vaccination, and those in the E compartment did not exhibit positive results.

In the random acquaintance referral method, we randomly selected 380 individuals per day in the S or E compartment (the same inclusion criteria as for the conventional method). However, the selected individuals were not the actual study participants of the trial, but one of their connecting neighbors was randomly chosen for the trial (“referral”). Upon the “referral,” those not in the S or E compartment were excluded. When we found a duplicate in referred nominees or could not find any relevant ones, for example, due to no connecting neighbors, we iterated the random selection process until we found an appropriate one. Therefore, we had 380 individuals per day to administer vaccines or placebos.

In the best acquaintance referral method, the individuals whose degree is the highest among the initially selected individuals’ connecting neighbor pool are referred and will be the study participants (one per each of the selected individuals) instead of randomly connecting neighbors in the random acquaintance referral method. Everything else was the same as the random acquaintance referral method. Note that self-loops are not allowed; therefore, initially selected individuals cannot be referred even if they have the highest degree among their neighbors.

In the all-seeing eye method, we selected 380 individuals per day who exhibited the highest degree, were in the S or E compartment, and were not selected previously. We expected this strategy to outperform the other three strategies since it vaccinates individuals with the highest risk of infection every day in theory. However, please note that this strategy is not feasible in the real-world setting since the network structure of all the 1,494,641 nodes is required. This method was prepared for a benchmark. If the performance of the methods, including the random and best acquaintance referral methods, which do not require prior network structure information, can be compatible with the all-seeing eye method, they would be appealing.

### 4. Vaccine efficacy trials and statistical analysis

Among the 380 individuals recruited every day (a total of 30,420 individuals by Day 80), half of them were randomly selected and vaccinated (vaccine group). On the other hand, the other half obtained a placebo.

To emulate the actual clinical trial setting, a second dose was administered on day 28,

**SI Table 1. Parameters for simulations**

| parameters | values |
| --- | --- |
| **Network Structure** | |
| Number of nodes (individuals) in the population | 1494641 |
| Edge weight | 0.165 |
| **Infectious Disease Dynamics** | |
| Number of the individuals assigned to the first day of the E compartment on Day 0 | 1500 |
| Number of the individuals assigned to the first day of the R compartment on Day 0 | 9099 |
| Number of imported cases (spontaneous infections) per week | 150 |
| Per-contact transmissibility | 0.04458 |
| Duration of the days in the E compartment | 3 days |
| Duration of the days in the I compartment, used as a mean of a geometric distribution | 3 days |
| Simulation length (assuming from May 1 to October 31, 2020) | 180 days |
| Asymptomatic ratio (assigned randomly) | 45% |
| Presymptomatic period (used as a parameter for p in a binomial distribution) | 0.5 |

and participants who were not in the susceptible ( S) or exposed (E) phase at that time were excluded. Ultimately, individuals who had not progressed to the post-symptomatic infectious ( I) compartment or beyond by day 42 were defined as the trial cohort.

We assumed a VE of 94.1% [2], which means per-contact transmissibility ($\beta$) was reduced by 94.1% (a so-called leaky vaccine):

$$P(\text{infection}) = 1 - (1 - p \cdot (1 - 0.941))^{X \cdot W},$$

where $p$ is the per-contact transmissibility , $X$ is the number of infectious connected neighbors, and $W$ denotes the edge weight representing connect intensity.

Note that VE gradually appeared between 14 and 42 days after vaccination, which followed the shape of the probit function with a mean of 0 and a standard deviation of 1.5. We also assumed VE could last until the end date of our simulations (our simulations were not a year-long but terminated by up to several months, and thus, the R $\rightarrow$ S compartment does not happen).

For statistical analysis, we used the Cox proportional hazards model. Here, we defined the cases as those falling into the post-symptomatic I compartment, which means that asymptomatic cases are not detected and, thus, cannot be categorized as cases. Those falling into the pre-symptomatic I compartment need to wait until they start exhibiting symptoms. We counted the cases found $\geq$42 days after vaccination as cases (primary endpoint) and did not count those found $\leq$ 42 days after vaccination, which we followed the procedure of Moderna's phase III trial [2]. In this study, Firth's penalized likelihood method was utilized to solve the non-convergence problem of the likelihood function that stems from the separation, which means all event times within a level are censored [4]. Here, the VE estimates showed a slight downward tendency due to the penalized likelihood method and temporal exposure dependence bias [1] (SI Fig. 2.), which does not affect the overall conclusion of the present articles.

### 5. Agent-based simulations and computing environments

In sum, we performed 200 iterations of the agent-based simulations. We used a single network structure (made elsewhere [3]). In each of the 200 iterations, we embedded four methods (conventional, random acquaintance referral, best acquaintance referral, and all-seeing eye methods) into the same network structure with different initial infection case assignments over the same network structure. We used Amazon EC2 M7a instances, R version 4.4.1, and its packages (e.g., igraph version 2.0.3) for computing.

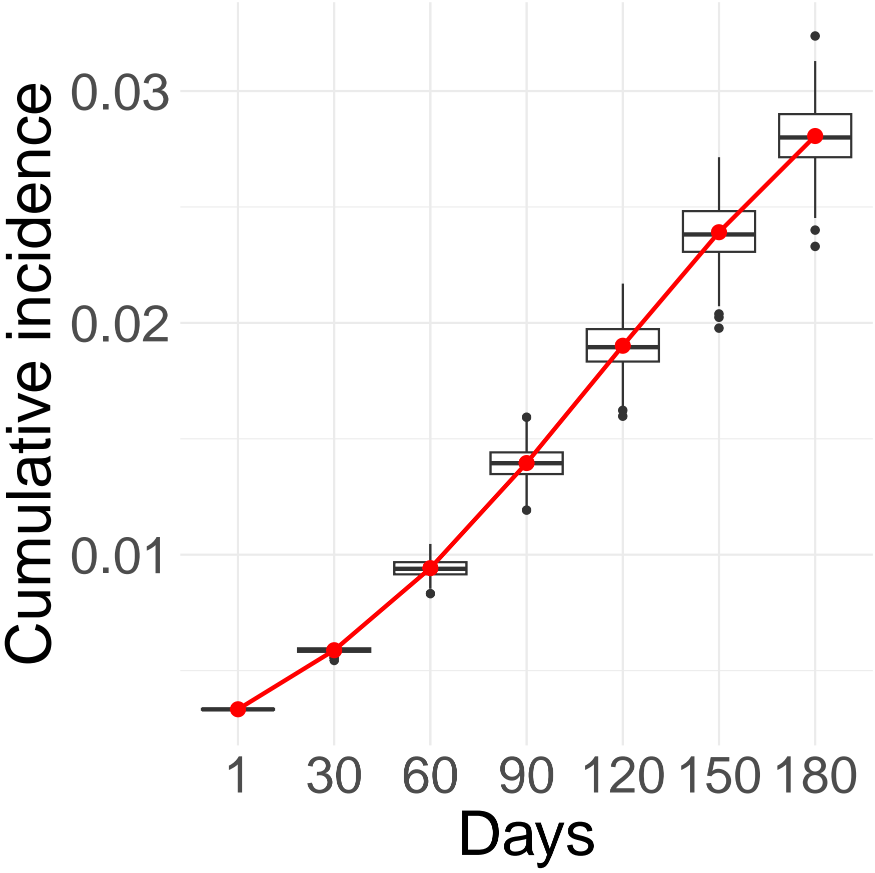


**SI Fig. 1. Cumulative incidences over 200 simulations.** Each box plot represents the distribution across 200 simulation runs at a given time point. Red dots indicate the mean cumulative incidences, and the red line connects these means over time.

### 6. Methodological limitations and challenges in the real-world setting

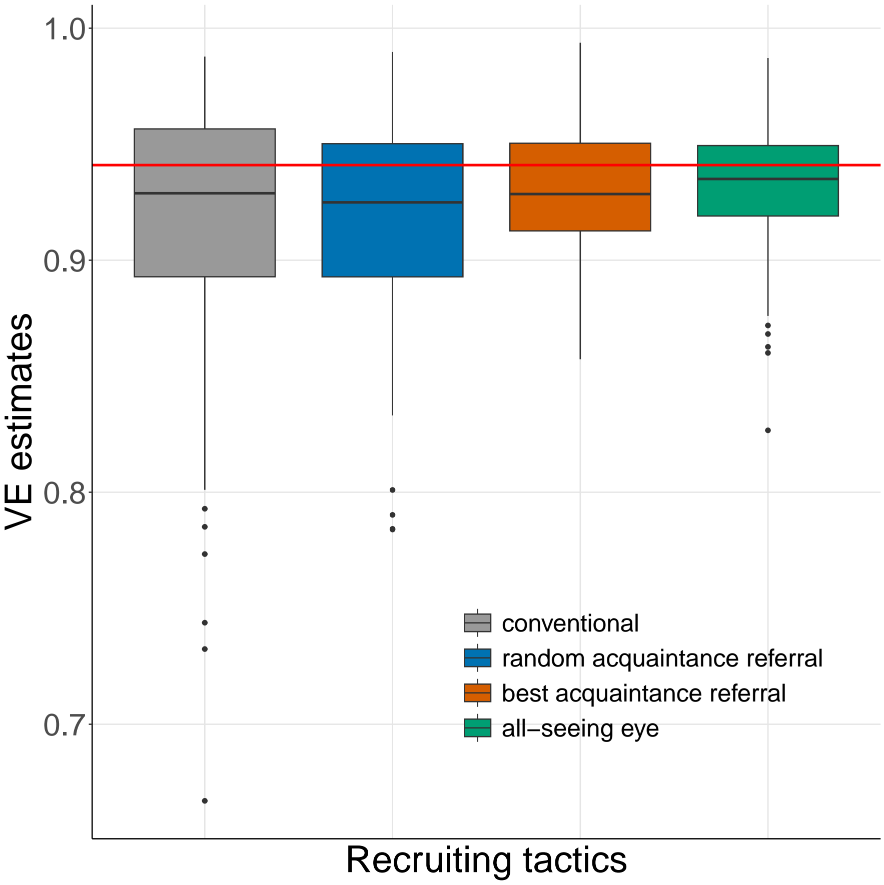


**SI Fig. 2. VE estimates.** Please note that the red horizontal line represents the true vaccine efficacy.

There are three major limitations and future directions. First, the nominees (actual enrolled participants) may be genetically or biologically different from the nominators (seed individuals) or random samples of the base population, potentially resulting from gene-culture coevolution [10, 5]. If this is the case, the estimate of VE among the nominees is different from that of the base population. Therefore, such equivalence needs to be evaluated to judge the external validity or generalizability of the proposed methods (this limitation is also present in convenience versus random sampling in clinical trials [6]).

Second, particularly with the best acquaintance referral method, there is no guarantee that seed individuals can nominate and help enroll the acquaintance with the highest risk of infection from their local social network. When enrolling in the VE trial, specific instructions should be given about the type of individuals the VE trial is looking for. However, sociological studies exploring how much people generally know about the behavioral patterns of their acquaintances (including their willingness to participate in trials they are not initially interested in) are needed. In addition, since the referred individuals are not initially interested in VE trials, the acquaintance referral methods may require a higher compensation than the conventional method.

Finally, institutions intending to implement these referral methods in real-world VE trials should engage with national regulatory authorities (e.g., the FDA) beforehand to discuss their acceptability. Such discussions may include a careful evaluation of potential benefits such as the rapid distribution of vaccines during a pandemic and potential drawbacks such as a compromise in the generalizability of the clinical trial population. At present, these methods remain theoretical and simulation-based, and their feasibility and applicability in real-world settings require further deliberation and the accumulation of additional scientific evidence, including evidence from bioethics and health economics. For example, in a hypothetical scenario where vaccine approval and distribution are accelerated by 5–17 days, this acceleration could save hundreds of thousands (or even millions) of lives. In contrast, if circumstances (e.g., a lull between the first and second waves of a pandemic) allow for a delay of a few weeks or even months, the relative prioritization of such benefits versus drawbacks at the policy level would shift markedly.
